# Developmental and hormonal moderation of phenotypic associations with autism polygenic risk scores in an ancestrally diverse adolescent cohort: a phenome-wide association study

**DOI:** 10.64898/2026.12.16.26370419

**Authors:** Adrianna P Kępińska, Seoyeon Lee, Chaoyu Liu, Laura M Huckins

## Abstract

**Background:** Autism is diagnosed more often in boys, but autism-associated traits may become more prominent in females during adolescence. Whether this reflects genetic predisposition, pubertal change, or both is unclear. We examined how sex, pubertal stage and sex hormones shape the phenotypic expression of polygenic predisposition to autism (common genetic variation) during adolescence.

**Methods:** We did repeated measures sex-stratified phenome-wide association studies of an autism polygenic score (ASD-PGS) in up to 7,771 participants of the Adolescent Brain Cognitive Development (ABCD) Study, at baseline and up to four annual follow-ups. Estimates from five ancestry groups were combined by random-effects meta-analysis. We tested ASD-PGS associations and interactions with pubertal stage (youth-reported Pubertal Development Scale), chronological age, salivary oestradiol (females) and testosterone (both sexes), with false discovery rate (FDR) correction for multiple testing.

**Findings:** ASD-PGS was associated with 16 phenotype–visit outcomes in females and three in males (q<0·05), with no overlap between sexes. In females, these were mainly co-occurring conditions: sluggish cognitive tempo, internalising symptoms, binge eating and hypersomnia. Interactions with pubertal stage (30 in females, 20 in males), oestradiol (147) and testosterone (68 in females, 182 in males) involved a largely separate set of phenotypes, chiefly suicidality, physical growth, injury, and substance use; age interactions were sparser. No interaction involved an autism-specific phenotype. Suicidal ideation showed the most consistent hormonal modification, varying with oestradiol in females and testosterone in males. Testosterone interactions with height were robust in both sexes, and with weight and waist circumference in males. Modification ran in both directions and was not specific to oestradiol.

**Interpretation:** The phenotypic expression of autism genetic liability in adolescence depends on sex, developmental stage, and hormonal context. Hormones modified co-occurring and functional outcomes rather than core autism features, supporting assessment for autism in adolescents, especially females, presenting with internalising, eating or suicidality concerns.

## Introduction

Adolescence is a pivotal period for sex differences in autism spectrum disorder (ASD). Although boys are diagnosed 3-4 times more often than girls in childhood,^1,2^ girls catch up during adolescence, and, in Sweden, the male-to-female ratio approaches 1:1 by early adulthood.^3^ It remains unclear how far this pattern reflects diagnostic bias or sex differences in presentation,^4^ societal factors,^5^ or neurobiological differences, such as a female protective effect whereby females may require a greater genetic load to develop ASD.^6^

A complexity is that sex is multifactorial. Men and women differ across multiple biological and physiological systems, experience different societal pressures, and have different access to diagnosis and healthcare. Each of these factors may shape diagnosis alone or in concert. Here we focus on the relationship between ASD genetic liability and sex, which does not preclude a role for other factors.

One clue to a biological basis for this sex difference comes from periods of major symptom change. Puberty is one such period: 30% of autistic adolescents show marked declines in adaptive functioning, which has been attributed to the confluence of pubertal hormones, neural reorganisation, and increasing social demands.^7^ In women, worsening ASD-related difficulties and co-occurring mental health conditions are also reported during other major hormonal shifts, including pregnancy,^8,9^ menopause,^10^ and throughout cyclical hormonal fluctuations.^11^ Together, these patterns suggest that sex hormones may shape how ASD is expressed.

Functional evidence supports this relationship, particularly for oestradiol. Oestrogen receptor β and aromatase expression are reduced in the frontal cortex of autistic individuals,^12^ and oestrogenic compounds reverse behavioural phenotypes in zebrafish carrying mutations in the ASD-associated gene *CNTNAP2*.^13^ Extending these findings, we recently demonstrated that 17β-oestradiol broadly normalised gene-expression changes caused by knockout of 13 genes associated with ASD and other neurodevelopmental conditions in human neurons. It also reduced network hyperexcitability for a subset of these genes in human neurons and zebrafish.^14^

Whether sex hormones modify how ASD genetic liability is expressed in humans has not, however, been tested at population scale. Polygenic scores (PGS) index common-variant ASD genetic propensity in individuals, regardless of diagnosis, and so sidestep diagnostic pathways that themselves differ by sex.^15^ Phenome-wide association studies (pheWAS) of ASD-PGS have identified associations beyond core autism features.^16,17^ However, these studies have not incorporated measures of pubertal or hormonal biology.

Addressing this gap requires genetic data, repeated hormone measurements, and broad phenotyping across puberty in the same individuals, information available in the Adolescent Brain Cognitive Development (ABCD) Study. ABCD follows 11,868 US children annually from age 9–10 years, with repeated assessments of mental and physical health, including ASD symptoms, alongside pubertal development and salivary oestradiol and testosterone.^18,19^ Using up to 7,771 genetically unrelated participants of five genetic ancestries, we conducted pheWAS at each of five annual timepoints. At each timepoint, we tested whether associations of ASD-PGS differed stratified by sex and were modified by pubertal stage, oestradiol, or testosterone, with chronological age and ADHD-PGS as comparisons. Together, these data allow us to examine the role of pubertal development and sex hormones in ASD symptomatology, alone and in concert with ASD genetic risk and biological sex.

## Results

### ASD polygenic score (ASD-PGS) associations with psychiatric symptoms differ by sex and age

To identify and characterise phenotypic associations with ASD-PGS, we performed a phenome-wide association study using a sex-stratified approach, meta-analysed across five ancestries. 16 significant (q<0.05) associations with ASD-PGS were identified in females (of 8,703 phenotypes; 0·2%) and 3 in males (of 9,053; 0·03%). No phenotype reached significance in both sexes, and associations changed over time (**Figure 2**).

**Figure 1.**
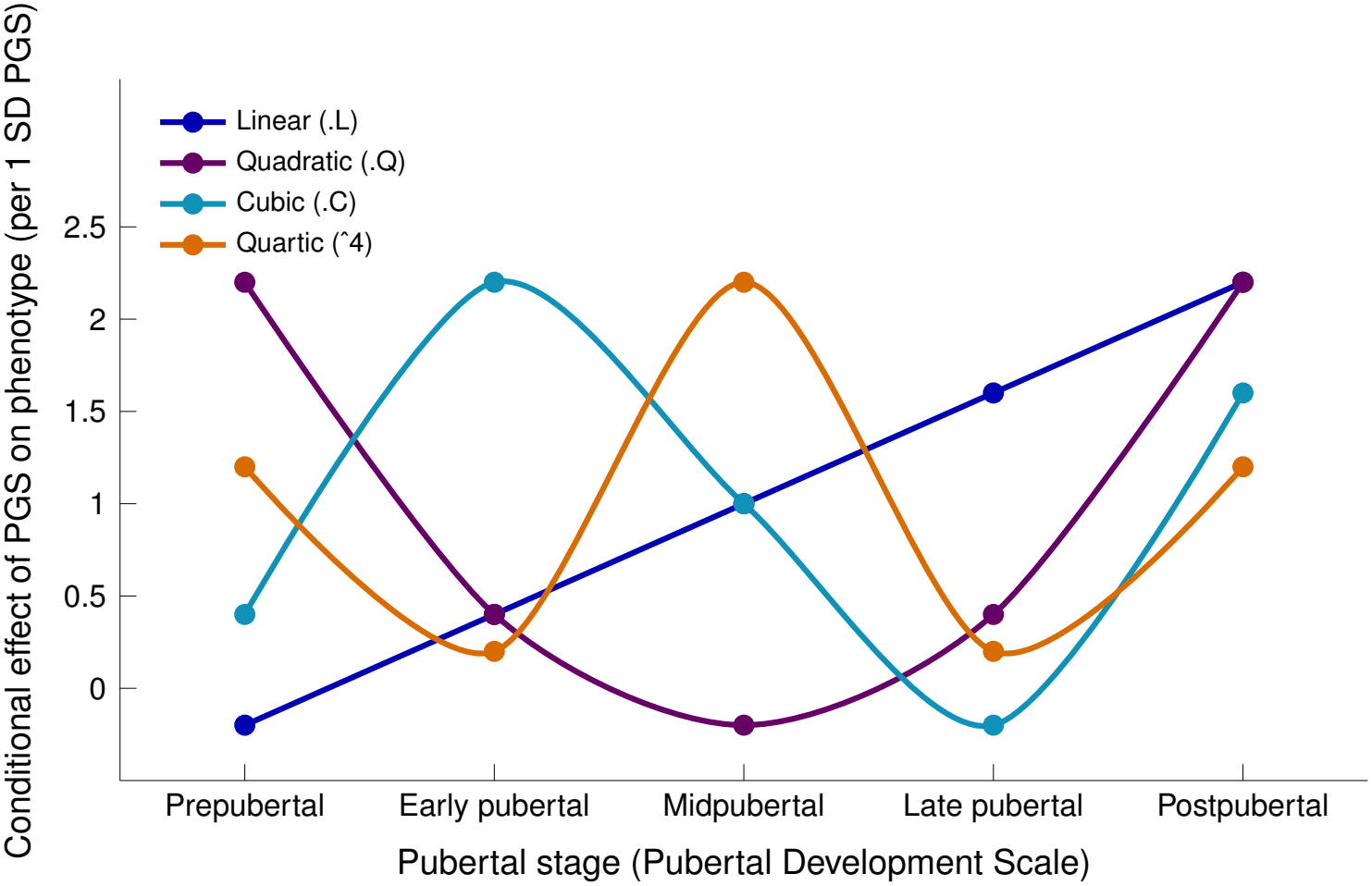
Illustration of orthogonal polynomial interaction terms for modelling genetic effects across pubertal stages. Pubertal stage was derived from the Pubertal Development Scale (PDS) and modelled as an ordered variable with five categories: prepubertal (physical changes have not begun), early pubertal (changes have barely started), midpubertal (changes are clearly underway), late pubertal (changes are nearly complete, or menstruation has started in girls) and postpubertal (development assessed by the scale is complete). An ordered variable with five levels yields four orthogonal polynomial contrasts: linear (.L), quadratic (.Q), cubic (.C) and quartic (^4). Their interactions with the polygenic score (PGS) capture distinct patterns of change in PGS–phenotype associations across puberty: a steady change (linear), one bend (quadratic), two bends (cubic) or three bends (quartic). The y-axis shows the conditional effect of the PGS on a phenotype at each pubertal stage, expressed as the change in the phenotype per 1 standard deviation (SD) increase in PGS (PGS were standardised to mean 0, SD 1). Each coloured line shows the pattern produced by a single polynomial term alone; observed trajectories are typically combinations of these. Values are hypothetical and for illustration only; they are not estimates from this study.

**Figure 2:**
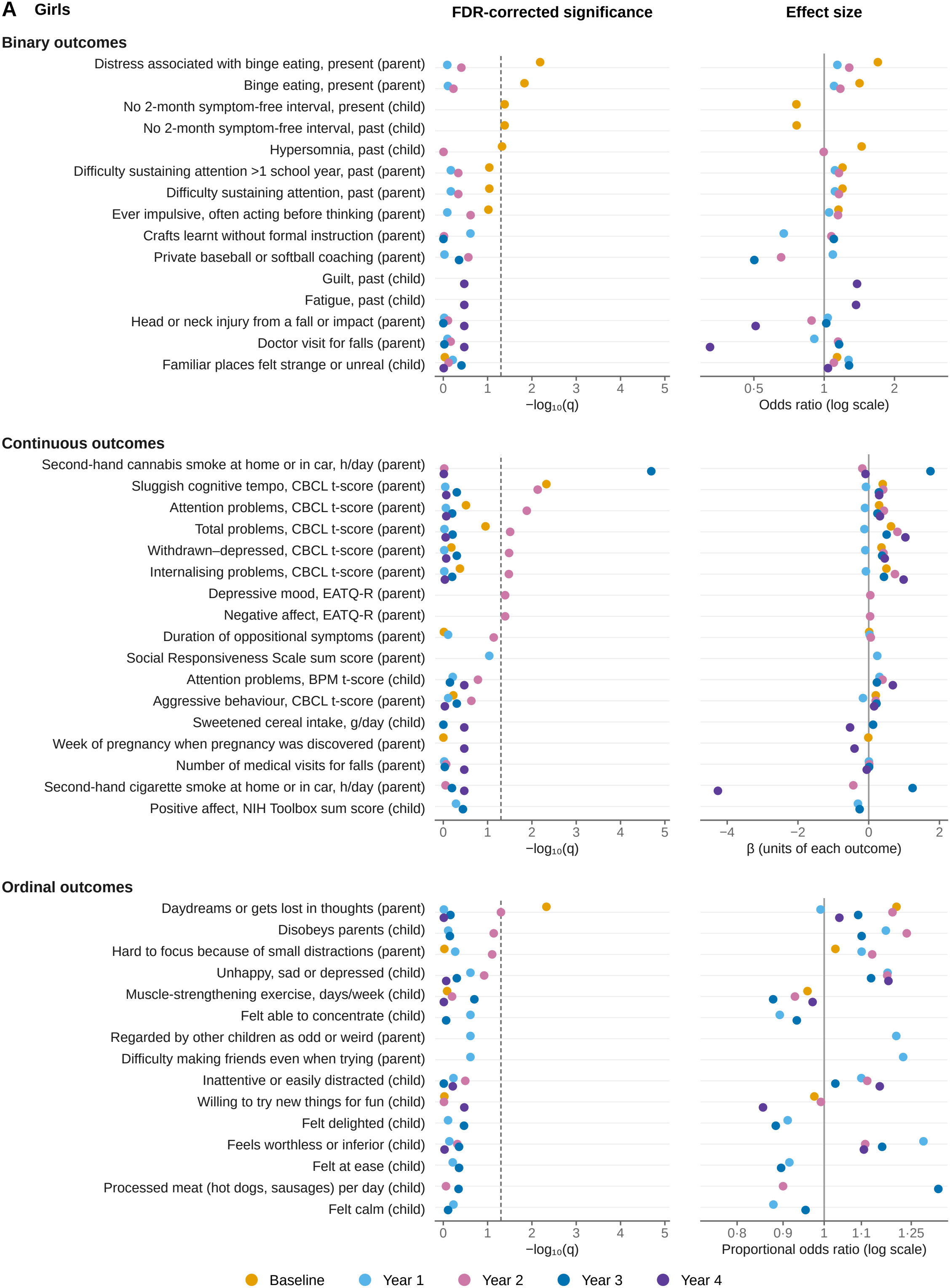
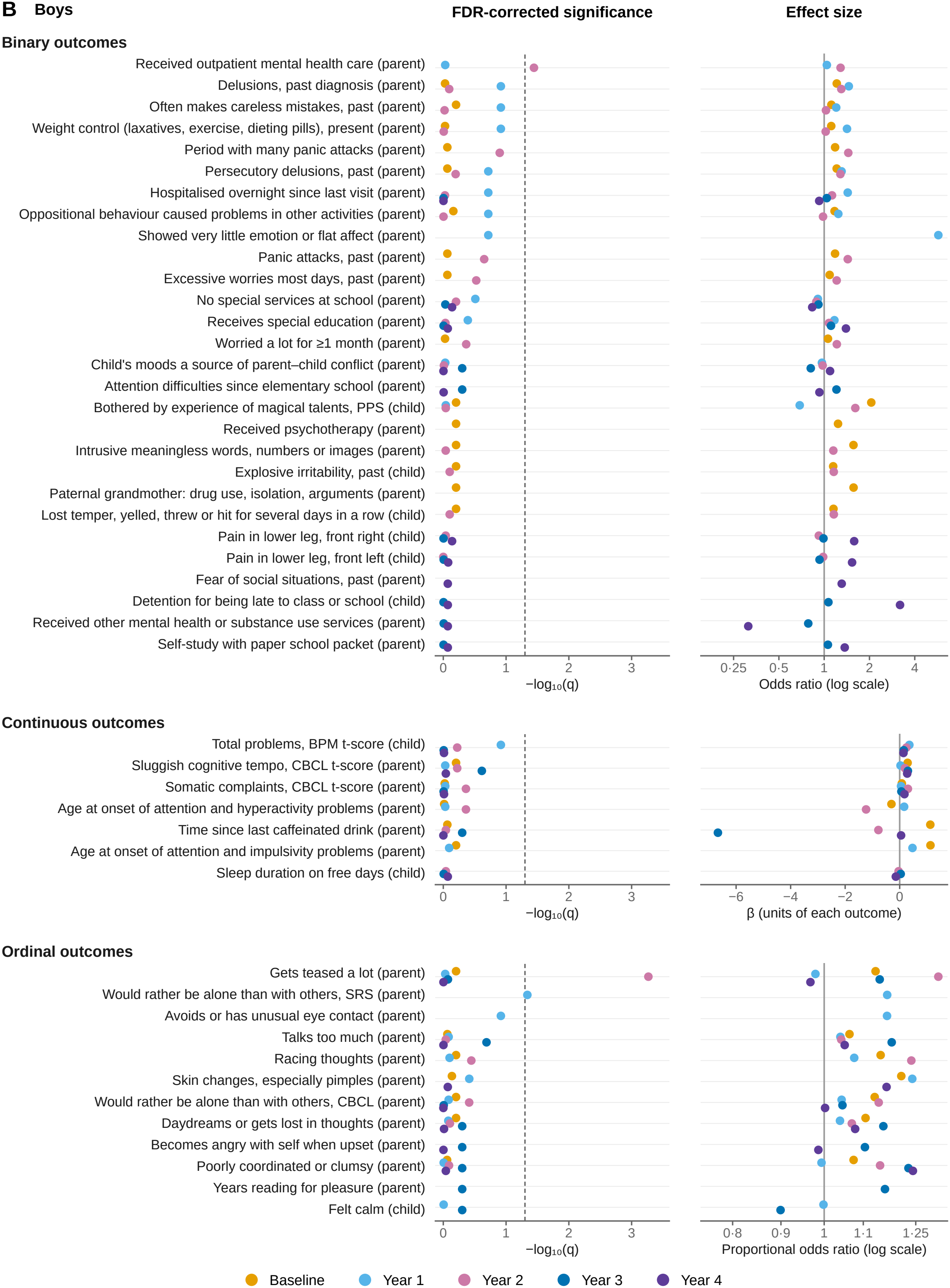
Phenotypes most strongly associated with the autism polygenic score in girls (A) and boys (B). For each of the five visits, the ten phenotypes with the lowest FDR-corrected q value were selected (ties broken by p value), giving 47 phenotypes in girls and 47 in boys; every visit at which a selected phenotype was measured is shown. In each panel, the left column shows statistical significance as −log10(q), with a dashed line at q=0·05, so dots to its right are FDR-significant. The right column shows the effect size per 1 standard deviation (SD) increase in ASD-PGS, with the grey line marking no effect: odds ratios for binary outcomes, β coefficients in the units of each outcome for continuous outcomes, and proportional odds ratios for ordinal outcomes. Within each outcome type, phenotypes are ordered by their lowest q value. Visits are shown in different colours and, within each row, are offset from baseline (top) to year 4 (bottom). Estimates are random-effects meta-analyses across ancestry groups, or single-ancestry estimates where only one group could be analysed; models that did not converge are not shown. Reporter (parent or child) is given in brackets. Abbreviations: ASD-PGS=autism spectrum disorder polygenic score. BPM=Brief Problem Monitor. CBCL=Child Behavior Checklist. EATQ-R=Early Adolescent Temperament Questionnaire–Revised. FDR=false discovery rate. NIH=National Institutes of Health. PPS=Prodromal Psychosis Scale. SD=standard deviation. SRS=Social Responsiveness Scale.

In females (figure 2A; Supplementary Table S1), higher ASD-PGS was associated with greater sluggish cognitive tempo and daydreaming at both baseline (BL) and year 2 (Y2). At BL, it was also associated with binge-eating symptoms and related distress, hypersomnia, and a lower likelihood of a 2-month depression-free interval. At Y2, associations included withdrawn–depressed behaviour, depressive mood, and negative affect, as well as attention and total problems. At Y3, ASD-PGS was associated with second-hand marijuana exposure in the home or a vehicle. In males (figure 2B), higher ASD-PGS was associated with a preference for solitary activity (Y1), being teased by peers, and outpatient mental health service use (Y2). Given the genetic overlap between ASD and ADHD,^20,21^ we repeated all models including ADHD-PGS; six of 16 associations in females and one of three in males remained significant (Supplementary Table S2).

### Pubertal stage and chronological age differentially modify ASD-PGS associations

Since associations between ASD-PGS and phenotypes changed over time, we next examined whether pubertal stage or chronological age modified the association between ASD-PGS and phenotypic outcomes. Pubertal stage alone as a predictor (without any genetic terms included in the models) was significantly associated with 181 phenotypes in girls and 50 in males (q < 0·05; Supplementary Table S3), spanning physical health, mental health, and substance use outcomes. There was, therefore, sufficient pubertal variation across the sample to detect interactions.

In females, 30 phenotypes were significantly associated with an interaction between ASD-PGS and pubertal stage (Table 2; Supplementary Table S4), two met the three-term criterion, both continuous: second-hand e-cigarette exposure (Y2; quadratic and cubic interactions) and number of times knocked unconscious (Y4; linear and quadratic interactions; single ancestry group). One showed a significant interaction and ASD-PGS main effect (fried potato consumption, Y3), 18 a significant interaction and pubertal stage main effect, and nine the interaction term alone. These included hair cannabidiol concentration (Y3) and substance use phenotypes at Y4 (prescribed stimulants; non-prescribed stimulants, pain relievers and anxiolytics; cannabis concentrates, synthetic cannabinoids, hallucinogens, inhalants, heroin or opium and other drugs; smokeless tobacco and other tobacco products; estimated e-cigarette and blunt use days). They also included mental and physical health phenotypes (BL: duration of social anxiety and agoraphobic avoidance, number of falls; Y2: number of friends of another gender; Y4: sleep hyperhidrosis) and food consumption (Y3: candy bars and potatoes; Y4: cereal). Eleven of the Y4 substance-use associations were estimated in a single ancestry group (AMR) with identical coefficients, indicating that they reflect a small number of individuals endorsing multiple items.

In males, interactions between ASD-PGS and pubertal stage were significantly associated with 20 phenotypes (Supplementary Table S4). One met the three-term criterion: number of sprains (Y3; significant linear, quadratic and cubic interactions). Four showed a significant interaction and ASD-PGS main effect, four a significant interaction and pubertal stage main effect, and 11 the interaction term alone. These spanned mental health (Y2: CBCL DSM-5 conduct problems, mental health hospitalisations, duration of eating-disorder behaviours), sleep (Y4: sleep latency, night wakings), injuries (Y3: sprains, other injuries), and substance use (Y2: second-hand tobacco and snus exposure; Y3: prescribed stimulant use, edible cannabis use days; Y4: alcohol use days, cannabis concentrates, and vaped cannabis use days and dose).

Chronological age was significantly associated with 380 phenotypes in females and 233 in males (main effect of age at average ASD-PGS, excluding age, pubertal and menstrual outcomes to avoid circularity; q<0·05; Supplementary Table S5), spanning mental health, physical health and substance use. Nevertheless, age × ASD-PGS interactions were sparser than pubertal stage interactions and largely non-overlapping with them. After excluding non-converged models, six associations remained in females and eight in males. One three-term finding emerged in each sex, both based on small samples: age at a head or neck injury requiring hospital or emergency treatment in females (Y3; n=28) and mental health hospitalisations in males (BL; n=24). The remaining associations were mostly two-term (females: four, including cannabidiol use at Y4; males: seven, including second-hand snus exposure at Y2, which was also significant in the pubertal stage analysis). No phenotype met the three-term criterion in both analyses.

### Oestradiol × ASD-PGS interactions

To test whether the pubertal interactions with ASD-PGS are driven by sex hormones, and whether any hormonal modification is specific to oestradiol or reflects broader sex-hormone biology, we examined oestradiol × ASD-PGS interactions in females and testosterone × ASD-PGS interactions in both sexes. Oestradiol was measured in females only.

#### Oestradiol

In females, 155 oestradiol × ASD-PGS interactions were FDR-significant, of which 148 came from converged models (Supplementary Table S6). Fifteen nominally met the three-term criterion. Five of these showed signs of model non-convergence and are not interpreted: suicidal ideation with intent to act, negative interpersonal impact of alcohol problems, drug use more than five times, time since last medication, and hair tetrahydrocannabivarin. Among the remaining ten, the interaction was positive for number of past suicide attempts (n=54) and negative for suicidal ideation. The others were number of serious wounds and bruises (Y2), meatball and beef dish consumption and waking before the alarm (Y3), and second-hand exposure to e-cigarettes, cannabis and prescription tranquillisers in the home (Y4), and maternal aunt’s drug use with marital consequences (BL). A further 58 associations showed a significant interaction and ASD-PGS main effect, 16 a significant interaction and oestradiol main effect, and 63 the interaction term alone.

### Testosterone × ASD-PGS interactions and cross-hormone comparison

Significant testosterone × ASD-PGS interactions were sparser in females (78; 68 converged) than in males (186; 182 converged; Supplementary Table S7). Nine associations in females (seven phenotypes) and 27 in males met the three-term criterion after excluding non-converged models. A further 29 females’ and 74 males’ associations showed a significant interaction and ASD-PGS main effect, 2 and 17 a significant interaction and testosterone main effect, and 28 and 64 the interaction term alone (Figure 3).

**Figure 3:**
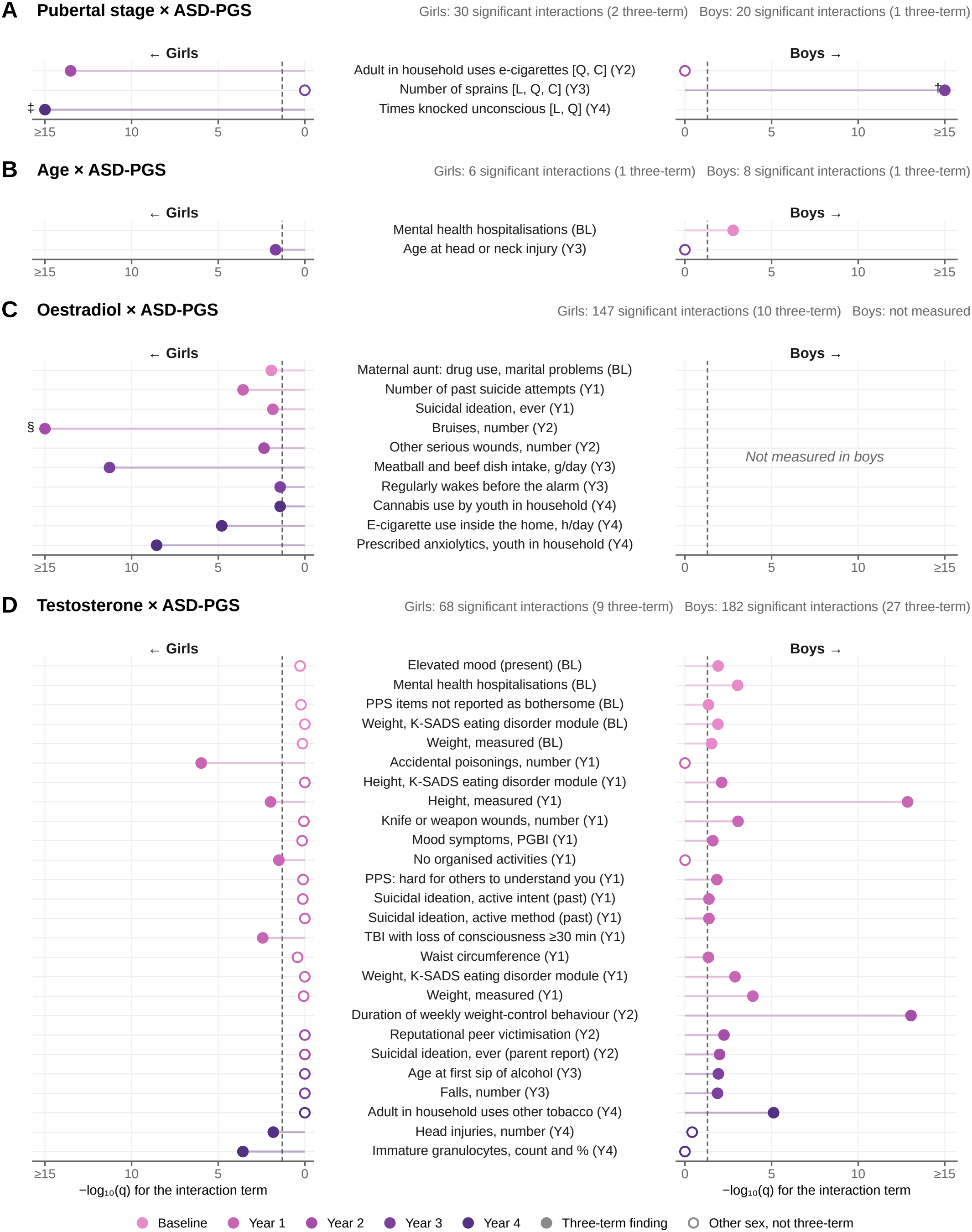
Interactions of the autism polygenic score with pubertal stage, age and sex hormones in girls and boys. Each panel shows the three-term findings for one moderator: phenotypes for which the ASD-PGS × moderator interaction, the ASD-PGS main effect and the moderator main effect were all FDR-significant (q<0·05) in at least one sex. Girls are plotted to the left and boys to the right of the phenotype labels, so that the same phenotype can be compared between sexes. Marker position gives −log10(q) for the interaction term (for pubertal stage, the most significant of the polynomial interaction terms); the dashed lines mark q=0·05. Colours show the visit. Filled dots are three-term findings in that sex; open dots show the same phenotype in the other sex, where it did not meet the three-term criterion; no dot means the model was not estimable or did not converge in that sex. The direction and size of each interaction are given in Supplementary Tables S4–S7. Counts beside each panel title give, for each sex, the phenotype–visit outcomes with an FDR-significant interaction in converged models (three-term findings in brackets). Repeated measurements of the same quantity (for example, height recorded twice and averaged) are shown once, as the averaged measure. For pubertal stage, letters in square brackets give the significant polynomial interaction terms. Oestradiol was measured in girls only. Interaction estimates are random-effects meta-analyses across ancestry groups, or single-ancestry estimates where only one group could be analysed. Values beyond the axis limit: † q=6×10⁻²⁴⁸; ‡ q=1×10⁻¹⁷; § q<10⁻³⁰⁰. Abbreviations: ASD-PGS=autism spectrum disorder polygenic score. BL=baseline. C=cubic. FDR=false discovery rate. K-SADS=Kiddie Schedule for Affective Disorders and Schizophrenia. L=linear. PGBI=Parent General Behavior Inventory. PPS=Prodromal Psychosis Scale. Q=quadratic. TBI=traumatic brain injury. Y1–Y4=years 1–4 of follow-up.

#### Pubertal growth

The most consistent findings across sexes concerned physical growth. In males, testosterone × ASD-PGS interactions were negative for repeated measurements of weight (BL, Y1), height (Y1) and waist circumference (Y1). In females, the testosterone interaction was negative for height (Y1). No growth measure met the three-term criterion for oestradiol. Height at Y2 showed a significant oestradiol interaction (q_int_=0·030) without a significant ASD-PGS main effect (q=0·058). This suggests that modulation of ASD genetic effects on growth is primarily testosterone-related.

#### Eating behaviours

In males, testosterone interactions were also negative for weight (BL, Y1) and height (Y1) recorded during the Kiddie Schedule for Affective Disorders and Schizophrenia (K-SADS) eating disorder interview, mirroring the growth findings. The interaction also met the three-term criterion for duration of eating-disorder behaviours (Y2), although this estimate was based on a single ancestry group (AMR) and the effect was small.

#### Mental health

In males, testosterone × ASD-PGS interactions were positive for mental health hospitalisations, elevated mood and the number of prodromal psychosis items not reported as bothersome (all BL). They were negative for General Behavior Inventory mood symptoms and for the prodromal psychosis item “hard time understanding you” (Y1). Oestradiol interactions with psychosis-spectrum outcomes in females did not meet the three-term criterion and varied in direction across visits (Supplementary Table S7): they were positive for hallucination items at Y1, and negative for hallucinations and perceptual disturbances at Y2 and for thought insertion at Y3.

#### Suicidality

In males, testosterone interactions were negative for past suicidal ideation with an active method and with active intent (Y1), and for parent-reported suicidal ideation (Y2). No testosterone interaction with a suicidality outcome met the three-term criterion in females. The oestradiol interaction in females was likewise negative for suicidal ideation (Y1), but positive for number of past suicide attempts (Y1). Hormone × ASD-PGS interactions may therefore differ between ideation and suicidal behaviour, although the attempt finding rests on a small sample (n=54).

#### Peer victimisation

In males, the testosterone interaction was negative for reputational peer victimisation (Y2).

#### Physical health and injury

In females, testosterone interactions were positive for traumatic brain injuries with loss of consciousness of 30 minutes or more and accidental poisoning (Y1), and for head injuries and immature granulocyte counts (Y4), and negative for non-participation in organised activities (Y1). In males, testosterone interactions were negative for knife or weapon wounds (Y1) and falls (Y3). Several of these findings rested on a single ancestry group with small effect sizes and should be interpreted with caution.

#### Substance use

In males, testosterone interactions were positive for age at first alcohol use (Y3) and negative for second-hand exposure to other tobacco products (Y4).

## Discussion

ASD-associated phenotypes and diagnoses^2^ are frequently considered more common in men; however, these symptoms may become more prominent in females during adolescence.^3^ Whether this reflects underlying genetic liability, biological change triggered by puberty, or both remains unclear. In this phenome-wide study of ancestrally diverse adolescents, ASD polygenic liability was associated with distinct phenotypes in females and males, largely comprising conditions that co-occur with autism rather than its core features. Pubertal stage and circulating sex hormones modified a further, largely separate set of associations, involving suicidality, pubertal growth, injury and substance use. This modification was not uniform: ASD-PGS associations were weaker at higher hormone levels for some phenotypes and stronger for others, and it was not specific to oestradiol.

The phenotypes associated with ASD-PGS on average were concentrated in females and correspond closely to conditions known to co-occur with autism or ADHD in autistic individuals: sluggish cognitive tempo,^22,23^ internalising symptoms, disordered eating,^24^ and sleep difficulties.^25^ That these emerged from a hypothesis-free scan of common-variant liability in a general-population cohort suggests such co-occurrences partly reflect shared genetic aetiology rather than arising solely as consequences of diagnosis, consistent with health-record findings that ASD-PGS relate to conditions beyond autism itself.^17^ After accounting for ADHD-PGS, six of 16 associations in females persisted (sluggish cognitive tempo, internalising symptoms, depressive mood and binge-eating symptoms). These were not the phenotypes that hormones modified, and no interaction involved an autism-specific phenotype. Hormonal modification of ASD genetic liability in adolescence therefore appears to operate not on the phenotypes most directly associated with that liability, but in domains relating to physical development, self-harm, and risk behaviour.

Interactions and main effects answer different questions. A main effect identifies a phenotype associated with ASD-PGS on average, whereas an interaction identifies an association whose strength depends on hormone level or pubertal stage. Interactions are therefore informative, including when neither main effect is significant, as a crossover interaction, positive at one end of the hormone range and negative at the other, produces a near-zero average effect. Three-term findings (statistically significant for main terms and the interaction term) are the most readily interpreted, whereas two-term and interaction-only findings indicate associations emerging only in particular hormonal or developmental contexts. We give most weight to findings replicating across hormones, sexes, ancestry groups, or timepoints. Two patterns meet this standard. First, suicidal ideation showed interactions with oestradiol in females and with testosterone in males. In females, the association between ASD-PGS and suicidal ideation depended on oestradiol level: it was positive at lower concentrations and diminished, or reversed, at higher concentrations. The interaction was consistent in direction in three of the four ancestry groups with data. In males, the pattern was similar: at low testosterone levels, higher ASD-PGS was associated with more ideation (past ideation with an active method or intent, and parent-reported ideation), and this association weakened as testosterone increased. In neither sex was ASD-PGS associated with ideation on average. At average ASD-PGS, higher oestradiol was itself associated with more ideation, so this finding reflects a reduced dependence of ideation on genetic liability rather than lower ideation overall. Weaker associations also did not uniformly imply lower risk: at low oestradiol levels, higher ASD-PGS was associated with fewer past suicide attempts, and the interaction ran in the opposite direction, although this was observed in only two ancestry groups and a small sample. Convergence across two hormones and both sexes nonetheless makes suicidality our strongest evidence that hormonal context shapes the expression of ASD genetic liability, and its clinical relevance is considerable, given a pooled prevalence of suicidal ideation of 34·2% among autistic individuals.^26^ Additionally, pubertal growth phenotypes, including weight, height and waist circumference, showed testosterone interactions in both sexes and were among the most statistically robust findings, though these may equally reflect the strong influence of testosterone on growth itself. Other findings rest on single phenotypes at single timepoints replicating in only one or two ancestry groups, including emergency department visits for loss of consciousness and sprain-related visits. Elevated joint hypermobility^27^ and motor coordination difficulties in autistic children^28^ offer plausible mechanisms, but ABCD measured neither. Finally, two robust main-effect findings, second-hand marijuana and e-cigarette exposure at home, describe the household, rather than the adolescent’s own behaviour, and may arise through parental genotype or family circumstances.

Our findings relate to experimental evidence that oestradiol modulates the effects of ASD-associated genes.^13,14^ In ABCD, oestradiol modified ASD-PGS associations across more phenotypes in females than testosterone did, and for suicidal ideation the ASD-PGS association was weaker at higher oestradiol levels, the direction expected if oestradiol dampened the expression of ASD genetic liability. However, modification was not consistent in a single direction: for number of past suicide attempts at the same timepoint, the association ran in the opposite direction, and the interaction correspondingly so. Testosterone also modified associations widely in both sexes, so moderation is not oestradiol-specific.

Early hormonal accounts of the sex difference in autism concern prenatal testosterone exposure and early oestrogen signalling,^29^ in the period when hormones organise lasting sex differences in the brain. Puberty is now recognised as a second organisational window;^30^ our findings address this later period. Prenatal and pubertal organisation are distinct processes. Our results do not explicitly address, and thus, neither support nor contradict theories of prenatal hormone exposure. Differences in genetic architecture also matter: experimental work targets rare, large-effect variants,^14^ whereas polygenic scores index common-variant liability. Finally, single annual salivary samples may capture hormone concentrations imprecisely, which may further attenuate true interactions. Our results therefore support the principle that sex hormones shape how ASD genetic liability is expressed during adolescence, but not a model in which oestradiol protects uniformly at population level.

These findings have implications for interpreting adolescent presentation, though not for individual prediction, for which PGS remain unsuitable.^31^ ASD genetic liability in females was related to phenotypes that are not core diagnostic features but that commonly bring autistic teenage females to clinical attention, such as internalising problems, depressive symptoms, or disordered eating.^32^ Because such presentations can delay recognition of autism in girls,^33–35^ our findings support considering autism as a possible underlying contributor rather than treating these presentations in isolation. We reported that associations varied across timepoints and pubertal stages, suggesting assessment at a single developmental point may be insufficient, particularly for girls, whose diagnoses concentrate in adolescence.^3^

Limitations should be considered. Our repeated cross-sectional design does not model within-person change. We examined oestradiol and testosterone because our question concerned the specificity of oestradiol-related moderation relative to the other major gonadal steroid; dehydroepiandrosterone additionally collected by ABCD, an adrenal androgen reflecting adrenarche, was not examined and would be informative in future work. Oestradiol was measured only in females, and we did not adjust for menstrual cycle phase due to differences in available menstrual cycle information between follow-ups. Nonetheless, cycle-related variation may contribute further imprecision in post-menarcheal participants which models should account for. ASD-PGS derives from European ancestry GWAS, which reduces its accuracy in other subsamples,^36^ and many findings replicated in only one or two ancestry groups. Effect sizes for the autism polygenic score are typically small, with a median correlation of 0·03 across phenotypes in a recent meta-analysis.^37^ Despite our FDR correction, individual findings, particularly those involving rare outcomes or supported only by an interaction term, require replication. Findings supported only by a significant interaction term require particular caution, as they may reflect crossover effects, model instability, or chance.

In conclusion, the phenotypic expression of ASD genetic liability during adolescence depends on sex, developmental stage and hormonal context. Hormonal modification did not involve autism-specific phenotypes, and attenuation of ASD-PGS associations was not confined to females or to oestradiol: for instance, associations with suicidal ideation were weaker at higher oestradiol in females and at higher testosterone in males. Alongside pubertal growth and receipt of clinical and educational support, this was among the findings best supported by the interaction data. If sex hormones contribute to a female protective effect across adolescence, our results suggest that the effect operates less through core autism features than through conditions co-occurring with ASD and functional outcomes that shape clinical presentation. Studies of genetic liability in adolescence should therefore account for pubertal and hormonal context.

## Methods

### Study design and participants

Our analysis uses data from the Adolescent Brain Cognitive Development (ABCD) Study (Data Release 5.1). ABCD enrolled 11,868 children from 21 U.S. sites to create a sample representative of the U.S. paediatric population.^38^ Children were aged 9-10 years between September 1, 2016 and August 31, 2018^18^, with follow-up assessments of mental and physical health, and substance use conducted on average every 12.6 months. The ABCD dataset includes genotype data generated using the Affymetrix Axiom Smokescreen Array and imputed with an ancestrally diverse TOPMED reference panel.^39^

We conducted independent pheWAS at each of the five timepoints: baseline and four subsequent follow-ups (through age 12-13). We restricted the samples to participants with available genetic data who were unrelated (no third-degree or closer relatives), and with sex assigned at birth limited to male or female due to insufficient sample size for other sex categories (n<10). Sex was defined as sex assigned at birth based on parent/primary caregiver report at baseline, as genetically inferred sex is not available in the ABCD data releases; however, parent-reported sex assigned at birth shows 99·9% concordance with youth self-report.^40^ Participants were primarily of European ancestry (57%), followed by admixed American (22.3%), African (18%) East Asian (EAS), and South Asian (SAS) ancestries; relatedness^39,41^ and ancestry^42^ were determined using genetic data (details in appendix pp 4–7). The final sample included 7,771 participants at baseline and 3,164 at 4-year follow-up. Sample sizes varied across waves primarily because we excluded related individuals at each timepoint (**table 1**). Attrition was 12.3% for males and 13% for females at year 3 follow-up. Year 4 included 3,164 participants (40.7% of the original cohort) because only this subset of ABCD data had been released at the time of analysis;^43^ this reduced sample size does not result from an overall sample attrition.

Pubertal stages and salivary hormone concentrations (testosterone in both sexes; oestradiol in females) increased with age, with mean testosterone rising from 31.75 to 107.77 pg/mL in males and 35.71 to 62.14 pg/mL in females from baseline to year 4, while mean oestradiol in females remained relatively stable (1.01 to 1.24 pg/mL).

A note on nomenclature and sex definitions in this manuscript. We note that sex is multifactorial and cannot be straightforwardly and uniformly defined. For the purposes of this manuscript, we include children who have available pubertal and hormone data (testosterone, oestradiol). We use sex assigned at birth as defined by the ABCD study (reported by parent/caregiver); gender variables and more nuanced sex and gender information originally included in ABCD are no longer available. We found concordance between listed sex, pubertal trajectories, and observed sex hormone levels; however, we note that oestradiol measurements were only performed in cisgender females. It is possible that some children listed as cisgender males may have had measurable oestradiol levels (i.e., as a result of some unreported intersex condition), but it is not possible to discern this from our data.

### Phenotypes

We examined outcomes from ABCD baseline and follow-up assessments across multiple modalities: clinical assessments (psychiatric and behavioural symptoms/diagnoses); adolescent self-report and parent-report questionnaires (e.g., hospital visits, leisure activities, substance use); physical measurements (e.g., vital signs, anthropometrics); and biological assays (e.g., hair toxicology, salivary hormones).

We identified and removed implausible values: ABCD-coded incomplete responses (555, 777, 888, 999, indicating “not administered”, “refuse to answer”, “question has not been asked due to previous question response,” “don’t know”, respectively); values outside valid response ranges outlined in questionnaire protocols; values exceeding ±3.5 standard deviations from the mean; and biologically implausible measurements (e.g., height decreases across timepoints). For hormone-specific quality control, we followed a protocol adapted from Herting et al.^19,44^ (appendix pp 10–12), which included verifying consistency between parent-reported sex of the youth and sample tube label, and removing values outside assay detection ranges (dehydroepiandrosterone: 5-1000 pg/mL; testosterone: 1-600 pg/mL; estradiol: 0.1-32 pg/mL).

We categorised phenotypes by measurement type: binary (provided by ABCD as presence/absence or case/control status based on established diagnostic thresholds), ordinal (e.g., symptom severity scales, ranked responses), or continuous (e.g., biomarker concentrations). To ensure adequate statistical power and prevent identification of individuals with rare characteristics, we excluded phenotypes that did not meet minimum sample size requirements: for binary phenotypes, ≥10 observations; for continuous phenotypes, ≥10 observations and ≥2 unique values of the outcome; for ordinal phenotypes, ≥100 total observations, ≥10 observations per response level, and ≥2 distinct response levels.

This research was conducted using de-identified data from the ABCD Study (https://abcdstudy.org), accessed through the National Institute of Mental Health Data Archive (NDA; https://nda.nih.gov/abcd/request-access) under Data Access Request #22772 (dataset identifier: Collection 2573). The ABCD Study protocol was approved by a central IRB at the University of California, San Diego, the ABCD Coordinating Center, with additional local IRB approval at selected data collection sites.^45^ Parents or guardians provided written informed consent, youth participants provided assent, and all participants consented to sharing of their data for secondary analyses (https://www.addictionresearch.nih.gov/frequently-asked-questions-abcd-study).

### Polygenic scores and genetic covariates

We applied standard quality control procedures to ABCD genetic data following recommendations for a stratified meta-analysis approach in ancestrally diverse populations.^46^ We filtered samples with >2% missingness and variants with >5% missingness and minor allele frequency <0.01. We filtered samples with >2% missingness and variants with >5% missingness and minor allele frequency <0.01, and applied HWE filtering within each ancestry group (p < 1×10^⁻⁶^) to avoid spurious exclusions due to population stratification. We assessed relatedness using PC-AiR and PC-Relate^47^ implemented in R package *GENESIS* (version; v2.34.0). PC-AiR identified an unrelated subset of samples using kinship (0.022) and divergence (-0.022) thresholds, which PC-Relate then used to estimate pairwise kinship coefficients for all sample pairs. We removed third-degree or closer relatives (π̂ > 0.2;^46^ appendix pp 5–6). We estimated genetic ancestry using ADMIXTURE^42^ (population K=5) with 1000 Genomes Project reference populations.^48^ We assigned participants to one of five ancestry groups (AFR, AMR, EAS, EUR, SAS) based on maximum likelihood thresholds.

We constructed PGS for autism spectrum disorder and attention-deficit/hyperactivity disorder using PRS-CS^49^ (v1.1.0, downloaded October 2024) with European-ancestry GWAS summary statistics^15,21^ on ABCD TOPMED-imputed data (hg38/GRCh38). Prior to calculation, we lifted the summary statistics over from hg19/GRCh37 to hg38/GRCh38 using MungeSumstats (v1.13.4) to match the TOPMed-imputed data. We set the global shrinkage parameter φ in PRS-CS to 1, to reflect the polygenic architecture of neurodevelopmental disorders, following the approach validated in a previous multi-biobank pheWAS with psychiatric PGS.^50^ We used 10,000 MCMC iterations with 5,000 burn-in which increase posterior effect stability between runs.^51^

We calculated autosome-specific scores (chromosomes 1–22), then combined them using PLINK (v1.9) with the *--score sum* option to generate genome-wide PGS for each individual. We standardised the resulting PGS within each ancestry group to a mean of 0 and standard deviation of 1 using the *scale()* function in R 4.4.1, given known limitations in PGS transferability across ancestries.^36^ This standardisation allows for the scores to be interpreted as standard deviation units relative to the ancestry-specific mean. We meta-analysed ancestry-specific results and included the first 5 PC-AiR principal components as covariates in all association analyses to further account for population stratification (appendix pp 8–9).

### Statistical analysis

We conducted sex-stratified PheWAS examining effects of the following predictors (exposures) on adolescent outcomes: (1) ASD-PGS (described above); (2) pubertal stage (ordinal variable^52^ ranging from 1=prepubertal to 5=postpubertal, based on youth self-report using the Pubertal Development Scale^53^, a questionnaire that categorises physical sexual maturation during puberty, comparable to clinical Tanner staging^54^); and (3) interactions between ASD-PGS and developmental or biological contexts: salivary oestradiol or testosterone concentrations (mean pg/mL across Salimetrics assays from two saliva samples collected at each yearly visit; oestradiol measurements were available in females only^52^); pubertal stage; chronological age (at yearly interview; months); and ADHD-PGS (described above).

We first examined ASD-PGS associations with phenotypes across the phenome in sex-stratified analyses. We then included ADHD-PGS as an additional main effect and an ADHD-PGS × ASD-PGS interaction term in all models, to account for the genetic overlap between ASD and ADHD^20,21^ and to determine which ASD-PGS associations reflected ASD-specific rather than shared genetic liability. We next examined pubertal stage × ASD-PGS interactions to capture the maturational window when hormonal moderation of ASD genetic risk would be expected. Chronological age × ASD-PGS served as a comparison for pubertal stage, testing whether associations reflected time effects rather than biological maturation. Finally, we examined oestradiol × ASD-PGS interactions in females to test whether oestradiol modulates ASD-related outcomes, and testosterone × ASD-PGS interactions in both sexes as a cross-hormone comparison to determine whether any oestradiol effects were hormone-specific or reflected broader sex-hormone biology.

We used the R *PheWAS*^55^ package for binary and continuous outcomes. We implemented ordinal logistic regression in the package *ordinal*^56^ for ordered categorical outcomes. These outcomes require modelling approaches that account for the hierarchical ordering of response levels without assuming equal intervals between them. For binary outcomes, we report odds ratios (ORs) and 95% confidence intervals. For continuous outcomes, we report beta coefficients (β) with 95% confidence intervals for meta-analysed results (two or more ancestries) and standard errors (SE) for single-ancestry results. For ordinal outcomes, we report proportional ORs (PORs) from the cumulative link model and 95% confidence intervals. PORs represent the odds of being in a higher category for each one-unit increase in the predictor. For models including ordinal puberty stage or puberty stage × ASD-PGS as predictors, results include orthogonal polynomial terms (schematic representation in Fig. 1) to capture linear (constant rate of change), quadratic (acceleration/deceleration), and non-monotonic (cubic and quartic) changes in genetic effects across puberty stages.

We adjusted all models for principal components 1-5. In pheWAS where the predictor included either puberty stage or hormone concentrations, we excluded PDS scores, age, hormone and PDS data from the list of pheWAS outcomes to avoid circularity. In all other pheWAS, hormone and puberty variables were retained as outcomes. In all pheWAS with genetic predictors, we stratified the sample into five ancestry groups and meta-analysed results using random-effects meta-analysis with restricted maximum likelihood estimation in the R package *metafor*^57^ (v4.6.0). Ancestry groups with insufficient sample sizes were automatically excluded from pheWAS. For models including ASD-PRS × context interaction terms, the main term of ASD-PRS, the main term of the context variable, and the product term were each meta-analysed separately. We conducted pheWAS analyses using puberty stage alone as a predictor on the full sample without ancestry stratification nor meta-analysis. Following meta-analyses, we applied Benjamini-Hochberg false discovery rate (FDR) correction for multiple testing at q < 0.05 (base R function *p.adjust*) within each sex and timepoint (e.g., baseline analyses with ASD-PRS as predictor in females and year 1 analyses with ASD-PRS × age interaction as predictor in males were corrected independently).

We report interaction results using multiple tiers of meta-analysed evidence, where available. The primary criterion requires only the interaction term to reach q < 0·05; we term this an interaction-only finding. Where the interaction term and the polygenic score main effect both reached q < 0·05, we term this a two-term finding, indicating that the moderated association co-occurs with an ASD-PGS main effect independent of the moderator. Where all three model terms (the interaction, ASD-PGS main effect, and moderator main effect) simultaneously reached q < 0·05, we term this a three-term finding. Findings where model estimates showed signs of non-convergence (binary outcomes with |β| > 10^⁶^ and SE > 10^⁵^ in a single-ancestry model, indicating complete separation in logistic regression) are noted and reported in the supplement only. We generated data visualisations with TikZ^58^ (Fig. 1) and the R package *ggplot2*^59^ (the remaining visualisations).

## Acknowledgments

Data used in the preparation of this manuscript were obtained from the Adolescent Brain Cognitive Development™ (ABCD) Study (https://abcdstudy.org), held in the National Institute of Mental Health (NIMH) Data Archive (NDA). NDA is a collaborative informatics system created by the National Institutes of Health to provide a national resource to support and accelerate research in mental health. ABCD is a multisite, longitudinal study designed to recruit more than 10,000 children aged 9–10 and follow them over 10 years into early adulthood. The ABCD Study® is supported by the National Institutes of Health and additional federal partners under award numbers U01DA041048, U01DA050989, U01DA051016, U01DA041022, U01DA051018, U01DA051037, U01DA050987, U01DA041174, U01DA041106, U01DA041117, U01DA041028, U01DA041134, U01DA050988, U01DA051039, U01DA041156, U01DA041025, U01DA041120, U01DA051038, U01DA041148, U01DA041093, U01DA041089, U24DA041123, and U24DA041147. A full list of supporters is available at https://abcdstudy.org/federal-partners.html. ABCD Consortium investigators designed and implemented the study and/or provided data but did not participate in the analysis or writing of this report. This manuscript reflects the views of the authors and may not reflect the opinions or views of the NIH, the submitters of original data to the NDA, or the ABCD Consortium investigators. The ABCD data repository grows and changes over time. The ABCD data used in this report came from ABCD Release 5.1 (DOI: 10.15154/Z563-ZD24).

We thank the Yale Center for Research Computing for computing resources on the McCleary cluster.

## Author contributions

APK: Conceptualization, Data curation, Formal analysis, Methodology, Software, Visualization, Writing – original draft. SL: Methodology, Writing – review & editing. CL: Methodology, Writing – review & editing. LMH: Conceptualization, Funding acquisition, Supervision, Writing – review & editing. Both authors approved the final manuscript.

## Data availability

ABCD Study data are available to qualified researchers through the NIMH Data Archive (https://nda.nih.gov/abcd) under an approved data use certification.

