## Supplementary material for "Developmental and hormonal moderation of phenotypic associations with autism polygenic risk scores in an ancestrally diverse adolescent cohort: a phenome-wide association study": Suppl Methods

**Supplementary Methods**

**The Adolescent Brain Cognitive Development℠ (ABCD) Study®: Study design and sample**

The Adolescent Brain Cognitive Development℠ (ABCD) Study® (https://docs.abcdstudy.org/latest/) is an ongoing longitudinal study of child brain development and health among adolescents in the United States of America between ages 9-10 at baseline, with the intention to follow up the sample until ages 19-20. The study is managed by the ABCD Research Consortium which consists of a Coordinating Center, a Data Analysis, Informatics & Resource Center (both at University of California San Diego), and 21 research (data collection) sites across the USA: Children’s Hospital Los Angeles, University of Southern California; Florida International University; Laureate Institute for Brain Research; Medical University of South Carolina; Oregon Health & Science University; SRI International; University of California San Diego; University of California, Los Angeles; University of Colorado Boulder; University of Florida; University of Maryland at Baltimore; University of Michigan; University of Minnesota; University of Pittsburgh; University of Rochester; University of Utah; University of Vermont; University of Wisconsin-Milwaukee; Virginia Commonwealth University; Washington University in St. Louis; and Yale University (see <https://abcdstudy.org/study-sites/> for additional details on each site and the site/centre principal investigators). The study was designed to have geographically, demographically, and socioeconomically diverse catchment areas.^1^ Participants were self-selected^2^ and recruited through school systems. For each site, schools were selected using stratified random sampling based on sex, race/ethnicity, socioeconomic status, and urbanicity, to ensure that the sample was representative of the general paediatric population and to reduce systematic sampling biases at the school level.^2^

Exclusion criteria for participation in the ABCD Study were: 1) child’s lack of English proficiency; 2) severe sensory, neurological, medical, or intellectual difficulties that would prevent the child from being able to follow the study protocol; 3) child not being able to undergo a magnetic resonance imaging scan at baseline.^3^

Participants and their caregivers were interviewed in a systematic manner, using questionnaires that collected demographic, lifestyle, family medical history, and environmental information, and participants underwent neuroimaging assessments and blood draws. Participants’ parents or legal guardians consented to link their extensive assessments including neuroimaging data, cognitive testing, biospecimens, behavioural measures, and environmental factors to their longitudinal health outcomes.^4^

A total of 11,878 participants aged 9-10 years at baseline (between September 1, 2016 and August 31, 2018) have been enrolled and are followed up at six-month to annual intervals. The original ABCD sample contains twins, other related individuals, and unrelated individuals. Currently, ABCD is in its data release 6.1, released in January 2026. Our study uses an earlier version, 5.1, released November 22, 2023.^5^

Our study restricts analyses to unrelated individuals only, following standard best practices for polygenic risk scoring (PRS) analyses. Closely related participants have more similar genomes than unrelated individuals, which may bias PRS estimates in analyses at a population level,^6^ and cryptic relatedness (distant relatives unknowingly retained in the sample) can artificially inflate PRS-phenotype association prediction accuracy.^7^

Additionally, our study only addresses participant measurements collected once per year, as the annual data are more complete than the measurements from every six months. We analysed measurements from five timepoints: a baseline and four follow-ups. The following total sample sizes of version 5.1 (with no exclusions, as originally provided by ABCD) were as follows for each time point: baseline (2016-2018): 11,868; year 1 (2017–2020): 11,220; year 2 (2018–2021): 10,908; year 3 (2019–2022): 10,123, year 4 (2020–2022): 4,688. The sample size at year 4 does not reflect sample attrition but the sample size as publicly released by ABCD in 2023, of half of the original cohort only.^5^

The ABCD sample targets incorporate an oversampling and undersampling of certain race groups compared to the percentage of the total US population aged 9-10, to meet the study design objectives (recruitment of Native American children and achieving better balance of African American children across study sites). Among the 9,515 single births at baseline, the oversampled samples included African American children (16.6% of the sample), Asian children (5.3%), and children of other races (of Native Hawaiian, Pacific Islander, Alaskan Native, American Indian and multiple races; 5.4%), with corresponding undersampling of white (49.5%) and Hispanic/Latino (23.2%) children.^1^

**Genetic datasets**

The ABCD Study includes two genetic datasets: the Affymetrix Axiom Smokescreen Array-genotyped dataset (hereafter: Smokescreen data) and a follow-up dataset comprising Smokescreen data imputed with the TOPMed panel (hereafter: TOPMed-imputed data). Basic quality control (QC) of both datasets, conducted by the ABCD Study members prior to public data release, has been described by Fan and colleagues.^8^

**Genetic quality control pipeline overview**

Additional QC was completed by APK prior to polygenic scoring, following existing best practice recommendations for diverse ancestry genome-wide association studies by Peterson et al.^9^ The workflow was divided into two streams: the first applied to Smokescreen data, the second to TOPMed-imputed data. Prior to QC, the Smokescreen data comprised unimputed hg19/GRCh37 genetic data containing 463,346 SNPs across 10,712 individuals; the TOPMed-imputed data comprised hg38/GRCh38 data containing 11,280,490 SNPs across the same 10,712 individuals. We used the Smokescreen data for relatedness estimation (detailed pp. 4–7), following the recommendation in the original ABCD pipeline,^8^ so that we could directly validate our QC outputs against those from the ABCD team. The TOPMed-imputed data were used for final ancestry-stratified QC.

**Quality control of ABCD genetic data and reference panel data**

For population structure analysis, we merged ABCD data with the 1000 Genomes Project Phase 3 reference panel from the PLINK resource repository (<https://www.cog-genomics.org/plink/2.0/resources>). We converted the files to a binary PLINK format and applied uniform QC filters to both datasets and their respective reference panels using PLINK2, excluding variants with more than 5% missingness (flag *--geno 0.05*), samples with more than 2% missingness *(--mind 0.02*), and variants with a minor allele frequency below 0.01 *(--maf 0.01*). Multi-allelic variants were additionally excluded from the reference panels *(--max-alleles 2*). This initial QC resulted in the removal of 954 Smokescreen samples due to missing genotype data.

The ABCD study genotyped participants across 9 batches and 22 collection sites. Differential missingness by batch and site was assessed using PLINK v1.9's *missing* function, with summaries computed in R (*dplyr* v1.1.2).^10^ All missingness rates fell below the established 2% exclusion threshold^9^ (site-level range: 0.35–0.47%); no batch- or site-specific exclusions were necessary.

To identify overlapping variants between ABCD and the 1000 Genomes reference panel, variant IDs were extracted from QC-passed .bim files using the Unix *cut* command, and SNP list intersections were computed in R using the *readr* (v2.1.4)^11^ and base R *intersect* functions. This yielded 449,718 overlapping SNPs for the Smokescreen (hg19) data and 6,062,851 for the TOPMed-imputed (hg38) data. Both datasets were then subset to overlapping SNPs using PLINK2's *--extract* flag before merging with the 1000 Genomes reference panel using PLINK v1.9's bmerge function *(--allow-no-sex*). Where multi-allelic variants were detected during merging, PLINK generated a *.missnp* file listing these variants; they were iteratively excluded and merging re-attempted until no such variants remained in the datasets. After merging, the Smokescreen data contained 449,718 variants across 13,216 individuals (10,712 ABCD + 2,504 1000 Genomes), and the TOPMed-imputed data contained 6,052,866 variants across 14,868 individuals. Duplicate variants were confirmed absent using PLINK v1.9's *--list-duplicate-vars --suppress-first* flags.

We then restricted analyses to autosomal variants (chromosomes 1–22). We excluded highly correlated, high-linkage disequilibrium (LD) regions^12^ (<https://github.com/meyer-lab-cshl/plinkQC/blob/master/inst/extdata/high-LD-regions-hg19-GRCh37.txt>; <https://github.com/meyer-lab-cshl/plinkQC/blob/master/inst/extdata/high-LD-regions-hg38-GRCh38.txt>) using PLINK's *--exclude range* flag with build-specific region files. LD pruning was performed using SNPRelate's (v1.36.0)^13^ *snpgdsLDpruning* function, with parameters matching those used by ABCD in their analyses implemented in the *GENESIS*^14^ package: the correlation method (*method = "corr"*), a 10 Mb sliding window (*slide.max.bp = 10e6*), and an LD threshold of √0.1 (*ld.threshold = sqrt(0.1)*)*,* equivalent to r² = 0.1.

We did not apply Hardy-Weinberg equilibrium (HWE) filtering at this stage. Following Peterson et al.'s recommendation,^9^ we applied HWE filtering after ancestry assignment (detailed in the next section), within ancestry-specific subgroups.

**Kinship estimation and principal component analysis**

Pairwise kinship coefficients were estimated using the KING-robust algorithm,^15^ implemented via SNPRelate *snpgdsIBDKING* function on the prepared LD-pruned merged Smokescreen dataset. The resulting kinship matrix was converted to a symmetric dsyMatrix format (*Matrix* package v1.7.0) for compatibility with the GENESIS package.

We performed the principal component analysis using PC-AiR (GENESIS v2.32.0)^16,17^, which accounts for both population structure and relatedness by partitioning samples into unrelated and related sets, computing PCs on the unrelated set, and projecting values for related individuals based on genetic similarity. PC-AiR was run on the Smokescreen LD-pruned SNP data using the KING kinship matrix, a kinship threshold of 0.0221 (the standard KING threshold for second-degree relatives) and a divergence threshold of -0.0221. Of 13,216 samples, 10,205 were classified as unrelated (7,782 ABCD participants plus 1,000 Genomes references) and 3,011 as related. We retained 50 PCs, which collectively explained 94.5% of variance, computed as the proportion of total variance accounted for by each eigenvalue. PC scores for unrelated ABCD participants were extracted for integration with phenotypic data.

To validate our relatedness estimates, we compared our PC-AiR-derived unrelated sample list with the list provided by ABCD as part of the data download, generated using similar GENESIS-based methods^8^ but without 1000 Genomes reference samples. Of the 7,782 ABCD individuals classified as unrelated in our analysis, 7,566 (97.2%) were also classified as unrelated by ABCD. To investigate the 216 discrepant individuals, we first checked whether early QC accounted for any differences: 478 of ABCD's unrelated individuals had been removed in our pipeline due to high genotype missingness (cf. page 3). For the remaining individuals, we examined their pairwise kinship coefficients by extracting the lower triangle of the KING matrix to avoid double-counting pairs and self-comparisons. We found that only 2 pairs exceeded the PC-AiR kinship threshold of 0.0221. This finding suggested that the remaining discrepancies were driven by divergence rather than relatedness. To confirm, we computed Euclidean distances between each discrepant individual's PC scores and the mean PC scores of the unrelated set, finding that all 132 remaining discrepant individuals exceeded the divergence threshold. These individuals were therefore flagged as ancestrally divergent from the main unrelated cluster, likely reflecting subtle differences in ancestry inference between analyses conducted with and without 1000 Genomes reference samples.

Following PC-AiR, pairwise relatedness coefficients were estimated using PC-Relate^17^ which accounts for ancestry by conditioning relatedness estimates on principal components. PC-Relate was run using GENESIS's *pcrelate* function on the LD-pruned Smokescreen SNPs, incorporating the first two PC-AiR principal components and the PC-AiR-derived unrelated set as the training sample.

From the PC-Relate output, we derived pairwise kinship coefficients, identity-by-descent probabilities (k0, k1, k2), PI_HAT (computed as k2 + 0.5 × k1, following PLINK's definition), and genetic relatedness as twice the kinship coefficient.

**Relatedness quality control**

Using the PC-Relate output, following Peterson et al.^9^, we identified cryptically related individuals using a π̂ threshold of 0.2, yielding 1,712 related pairs. We classified relationship degree based on genetic relatedness thresholds: 1st degree (>0.354), 2nd degree (0.177–0.354), and 3rd degree (0.0884–0.177), identifying 1,584 first-degree, 366 second-degree, and 16,138 third-degree pairs. All pairs had sufficient SNP counts (≥10,000) indicating no technical artifacts.

**Admixture analysis and ancestry assignment**

We performed model-based ancestry inference using ADMIXTURE v1.3.0^18^ on the LD-pruned dataset merged with 1000 Genomes reference samples. ADMIXTURE models each individual's genome as a mixture of *K* ancestral populations, estimating individual-level ancestry proportions.

We ran ADMIXTURE across *K* = 1–10 using 10-fold cross-validation (*--cv* flag) and 32 threads (*-j32*), extracting cross-validation (CV) errors from log files using *grep*. Lower CV values indicate better model fit. CV error decreased from *K* = 1 (0.538) to *K* = 9 (0.499), with minimal improvement beyond *K* = 7 (0.499). Given that the 1000 Genomes Project comprises five continental super-populations (African, AFR; American/admixed, AMR; East Asian, EAS; European, EUR; South Asian, SAS) and the plateau in CV error reduction, we selected *K* = 5 for final ancestry inference.

ADMIXTURE was run at *K* = 5, producing a Q matrix of ancestry proportions (one row per individual, five columns per ancestral component). Sample IDs were appended from the corresponding *.fam* file, and ABCD participants were distinguished from 1000 Genomes reference samples by ID prefix (ABCD: "NDAR"; 1000 Genomes: "HG" or "NA").

To label the five components, we merged ancestry proportions with 1000 Genomes population labels (available at: <https://ftp.1000genomes.ebi.ac.uk/vol1/ftp/release/20130502/integrated_call_samples_v3.20130502.ALL.panel>) and examined the distribution of each component within known reference super-populations. Component-to-ancestry assignments and classification thresholds were determined by identifying a reproducible value that maximised correct classification of reference samples while minimising misclassification (Table S1).

**Table S1: ADMIXTURE component assignments and ancestry classification thresholds for five superpopulations.**

| Component | Ancestry | Threshold | Reference sample classification |
| --- | --- | --- | --- |
| V1 | American (AMR) | > 0.05 | 346/347 AMR samples exceeded threshold |
| V2 | East Asian (EAS) | > 0.70 | 504/504 EAS samples exceeded threshold |
| V3 | European (EUR) | > 0.88 | 503/503 EUR samples exceeded threshold; 3 AMR samples also exceeded threshold |
| V4 | African (AFR) | > 0.40 | 659/661 AFR samples exceeded threshold; 3 AMR samples also exceeded threshold |
| V5 | South Asian (SAS) | > 0.50 | 489/489 SAS samples exceeded threshold; minimal overlap with other populations |

Ancestry was assigned hierarchically using the order: SAS, EAS, AFR, EUR, AMR, ensuring individuals with clear primary ancestry were classified first, with the admixed AMR category serving as the default for individuals not meeting any other threshold.

Among ABCD participants, ancestry assignment yielded: 2,055 AFR, 2,796 AMR, 161 EAS, 5,649 EUR, and 51 SAS. For each ancestry group, we extracted the corresponding ABCD participant IDs and generated PLINK-formatted ID lists (FID and IID columns, with FID set equal to IID) for use in downstream ancestry-stratified QC.

**[See pdf ABCDwithImputedPopulationLabels_CombinedPCA.pdf]**

Supplementary Figure SX. Genetic ancestry stratification of ABCD Study participants. Principal component analysis (PCA) plots showing PC1 vs PC2 (top), PC1 vs PC3 (middle), and PC2 vs PC3 (bottom) for ABCD participants (circles) and 1000 Genomes Project reference samples (triangles), coloured by imputed ancestry group. Ancestry groups were assigned using ADMIXTURE (K=5) with the following maximum likelihood thresholds derived from 1000 Genomes superpopulation reference clusters: South Asian (SAS) > 0·50, East Asian (EAS) > 0·70, African (AFR) > 0·40, European (EUR) > 0·88, with remaining participants assigned to Admixed American (AMR). ABCD participants cluster with their respective 1000 Genomes reference populations across all principal component comparisons, supporting the validity of the ancestry assignments.

**Ancestry-stratified quality control**

Following ancestry assignment on the Smokescreen data, we performed QC within each of the five ancestry groups separately using the TOPMed-imputed hg38 data. Each ancestry-specific dataset was extracted from the full imputed dataset using PLINK v1.9's *--keep* function with the ADMIXTURE-derived ID lists.

Within each ancestry group, we applied the same initial QC filters as the pre-merge analysis (*--geno 0.05, --mind 0.02, --maf 0.01*), restricted variants to autosomes (chromosomes 1–22), and excluded the same high-LD regions used in the global analysis. No duplicate variants were detected in any ancestry group. We then calculated inbreeding coefficients (F_het_) using PLINK's *--het* function and removed samples with | F_het_ | > 0.2, which may indicate sample contamination, poor DNA quality, or inbreeding. Finally, within each ancestry group, we applied HWE filtering using PLINK's *--hwe* flag, excluding variants with a HWE p-value below 1×10⁻⁶.

We did not perform sex discordance checks as part of the genetic data quality control because ABCD PLINK files do not contain genetic sex information, as detailed in the ABCD Study documentation (https://docs.abcdstudy.org/v/6_0_0/documentation/non_imaging/).

**Genetic principal components as covariates**

We retained the first five principal components derived from PC-AiR as covariates for use in downstream association analyses to account for residual population stratification within each ancestry group. PC scores were extracted from the PC-AiR output for unrelated ABCD participants only, as related individuals were projected onto the PC space rather than used in its derivation.

**Polygenic scoring**

**GWAS summary statistics and liftover**

We calculated polygenic scores (PGS) for autism spectrum disorder (ASD) and attention-deficit/hyperactivity disorder (ADHD) separately, using the largest available GWAS summary statistics for each condition, obtained from the Psychiatric Genomics Consortium repository (<https://pgc.unc.edu/for-researchers/download-results/>) in November 2023. Both sets of summary statistics were derived from European ancestry samples; no sufficiently powered multi-ancestry or non-European GWAS were available at the time of analysis. As the summary statistics were originally mapped to genome build hg19/GRCh37, we performed liftover on to hg38/GRCh38 to match the TOPMed-imputed data using the MungeSumstats package^19^ (v1.13.4) in R. Variants that could not be lifted over were excluded.

**PRS-CS use rationale and parameters**

To generate polygenic scores, we used PRS-CS (v1.1.0, downloaded October 2024). PRS-CS^20^ (<https://github.com/getian107/PRScs>) is a Bayesian polygenic scoring method which uses GWAS summary statistics and an external LD reference panel to account for local LD patterns between SNPs. PRS-CS places a continuous shrinkage prior on SNP effect sizes from GWAS summary statistics to shrink small effect sizes towards zero and retain large effects. This technique preserves SNPs, unlike models which apply a fixed p-value to retain selected SNPs for PRS. The degree of shrinkage is controlled by a global parameter φ. We set φ = 1, which places minimal shrinkage on SNP effect sizes and is thus appropriate for highly polygenic disorders. We followed a successful application of PRS using the same parameter value to multi-biobank prediction of schizophrenia,^21^ which, similar to ASD and ADHD, has a complex polygenic architecture. We used the European ancestry LD reference panel provided with PRS-CS, which matches the ancestry of the GWAS discovery samples. We ran 10,000 MCMC iterations with 5,000 burn-in steps to ensure posterior effect size stability across runs.^22^ All other PRS-CS parameters were left at their default settings.

**Score calculation and standardisation**

We applied posterior effect sizes from PRS-CS to TOPMed-imputed genotype data to calculate chromosome-specific scores for each unrelated individual in ABCD. For each individual *i*, the PGS was calculated as the sum of the products of the posterior effect size (β̂ⱼ) and the individual's genotype at each SNP (xᵢⱼ, coded as 0, 1, or 2 risk alleles under an additive model), across all *j* SNPs on autosomes 1–22:

PGSᵢ = Σⱼ β̂ⱼ · xᵢⱼ

Equation 1. Polygenic risk score (PGSᵢ) calculation.

To complete the calculation, we used PLINK v1.9's *--score sum* flag. Chromosome-level scores were then summed across all autosomes to produce a genome-wide PGS per individual. PGS were standardised to a mean of 0 and standard deviation of 1 separately within each ancestry group using R's *scale()* function. This standardisation enables interpretation of PRS as standard deviation units relative to the ancestry-specific mean.

**Phenotype quality control**

**Phenome-wide phenotype quality control**

Prior to analysis, we inspected each phenotype visually and numerically for implausible values. This included examining distributions by plotting data with histograms for each variable prior to exclusion decisions, as well as calculating means, and ranges to identify values that were biologically implausible, outside valid response ranges specified in ABCD questionnaire protocols, or likely to represent data entry errors. ABCD-coded incomplete responses (555 = not administered, 777 = refuse to answer, 888 = question has not been asked due to previous question response, 999 = don't know) were recoded as missing. Values exceeding ±3.5 standard deviations from the mean were excluded as likely outliers. We applied additional quality control to salivary hormone and Pubertal Development Scale data, as detailed in the next two sections.

**Salivary hormone quality control**

Salivary hormone data were available for dehydroepiandrosterone (DHEA), testosterone, and oestradiol, each collected twice at each study appointment (replicate 1 and replicate 2) across all five timepoints. Quality control was applied separately to each timepoint, following the protocol described by Herting et al.,^23,24^ with two modifications detailed below.

**Sex concordance check**

Saliva samples in the ABCD Study are collected using colour-coded tubes (pink/purple for female-assigned participants, blue for male-assigned participants), with research assistants recording notes on collection quality at the time of sampling to flag potential issues such as insufficient sample volume, visible contamination, or procedural deviations. Following Herting and colleagues,^23^ we verified concordance between tube colour and the child's sex assigned at birth (1 = male, 2 = female, 3 = intersex), obtained from parent-reported demographic data as recommended in the ABCD Study documentation (<https://wiki.abcdstudy.org/release-notes/non-imaging/genetics.html>). Where concordance could not be confirmed, due to a mismatch between tube colour and recorded sex, child’s intersex status, collection problems, or missing sex, we set up hormone values to NA (not available). Unlike in the Herting et al. protocol, participants with unavailable/removed hormone data were not removed from the sample entirely. Hormone measurements represent only a subset of the variables examined in our study. Retaining these participants ensures that their data are included in analyses which do not address hormones.

**Collection error flagging**

Research assistant notes on saliva collection quality were recorded by ABCD study staff across five variables in the ABCD dataset. We summed the variables into a composite error score. In the original Herting et al. protocol, based on ABCD data release 2.0.1, records were flagged using a threshold of score > 5, likely reflecting the coding of note variables in that release. As these variables are coded as binary (0/1) in ABCD data release 5.1, the maximum possible score is 5; we therefore applied a more stringent threshold, flagging any record with at least one noted collection problem (score ≥ 1). We did not exclude flagged records outright but used them to identify potentially affected hormone values for range-based exclusion (described below).

**Assay detection range filtering**

For each hormone, we set to zero the following values: below the lower limit of assay sensitivity or flagged as quantity not sufficient or none detected, consistent with Herting et al. Values outside the valid Salimetrics assay detection ranges were then set to NA, but only for samples that also had a collection error flag. Detection ranges applied were: DHEA: 5–1,000 pg/mL; testosterone: 1–600 pg/mL; oestradiol: 0.1–32 pg/mL.

**Replicate averaging**

For each hormone, we computed a mean value from the two replicates. If one replicate was missing, we used the available replicate. If both replicates were missing, we set the mean to NA.

**Pubertal Development Scale quality control**

The ABCD Study includes two versions of the Pubertal Development Scale (PDS): a youth self-report version (*ph_y_pds*) and a parent-report version (*ph_p_pds*). We processed both versions identically across all five timepoints. As the ABCD-provided PDS summary scores were found to be largely missing or inconsistent, we recalculated the pubertal stage from the underlying item-level responses, following the scoring algorithms developed by Petersen and colleagues.^25,26^ Response codes indicating incomplete or refused responses (777 and 999) were first recoded as NA (missing data).

**Female scoring**

For girls, pubertal stage was derived from two items, each rated on a 4-point scale (1 = have not yet started, 2 = barely started, 3 = definitely underway, 4 = seems complete): body hair growth and breast development. These were summed into a composite score (range 2–8), combined with menstruation status (0 = no, 1 = yes). Stages were assigned as follows: prepubertal (composite = 2, no menstruation); early puberty (composite = 3, no menstruation); mid puberty (composite = 4–6, no menstruation); late puberty (composite = 3–7, menstruation onset); post puberty (composite = 8, menstruation onset). Participants with missing data on any required item were assigned NA.

**Male scoring**

For boys, pubertal stage was derived from three items summed into a composite score: body hair growth, voice change, and facial hair growth. Stages were assigned as follows: prepubertal (composite = 3); early puberty (composite 4–5); mid puberty (composite 6–8); late puberty (composite 9–11); post puberty (composite = 12). Participants with missing data on any required item were assigned NA.

**Validation**

Recalculated scores were compared against ABCD-provided summary variables. For both sexes and both child and parent versions, our recalculated scores showed complete agreement with the ABCD-provided alternative summary variable, confirming the accuracy of our recalculation. The recalculated scores replaced the original ABCD-provided values for all downstream analyses.
