## Supplementary material for "Developmental and hormonal moderation of phenotypic associations with autism polygenic risk scores in an ancestrally diverse adolescent cohort: a phenome-wide association study": Table 1

**Table 1:** Participant characteristics at each timepoint, by sex

|  | **Baseline (2016–18)** | | **Year 1 (2017–20)** | | **Year 2 (2018–21)** | | **Year 3 (2019–22)** | | **Year 4 (2020–22)**^*^ | |
| --- | --- | --- | --- | --- | --- | --- | --- | --- | --- | --- |
|  | **Males** | **Females** | **Males** | **Females** | **Males** | **Females** | **Males** | **Females** | **Males** | **Females** |
| Participants, n (% of baseline) | 4106 (100%) | 3665 (100%) | 3884 (94·6%) | 3451 (94·2%) | 3805 (92·7%) | 3357 (91·6%) | 3600 (87·7%) | 3187 (87·0%) | 1683 (41·0%) | 1481 (40·4%) |
| Genetic ancestry |  |  |  |  |  |  |  |  |  |  |
| European | 2336 (56·9%) | 2101 (57·3%) | 2263 (58·3%) | 2044 (59·2%) | 2227 (58·5%) | 1988 (59·2%) | 2137 (59·4%) | 1896 (59·5%) | 1057 (62·8%) | 883 (59·6%) |
| African | 716 (17·4%) | 685 (18·7%) | 638 (16·4%) | 610 (17·7%) | 622 (16·3%) | 595 (17·7%) | 542 (15·1%) | 529 (16·6%) | 190 (11·3%) | 228 (15·4%) |
| Admixed American | 939 (22·9%) | 800 (21·8%) | 874 (22·5%) | 723 (21·0%) | 847 (22·3%) | 705 (21·0%) | 818 (22·7%) | 695 (21·8%) | 386 (22·9%) | 337 (22·8%) |
| East Asian | 86 (2·1%) | 60 (1·6%) | 82 (2·1%) | 56 (1·6%) | 84 (2·2%) | 53 (1·6%) | 78 (2·2%) | 50 (1·6%) | 38 (2·3%) | 26 (1·8%) |
| South Asian | 29 (0·7%) | 19 (0·5%) | 27 (0·7%) | 18 (0·5%) | 25 (0·7%) | 16 (0·5%) | 25 (0·7%) | 17 (0·5%) | 12 (0·7%) | 7 (0·5%) |
| Age, months |  |  |  |  |  |  |  |  |  |  |
| Mean (SD) | 119·0 (7·4) | 118·6 (7·4) | 131·1 (7·6) | 130·7 (7·7) | 144·2 (7·9) | 143·9 (8·1) | 155·0 (7·7) | 154·5 (7·7) | 168·9 (8·1) | 168·3 (7·9) |
| Range | 107–133 | 107–132 | 117–149 | 117–149 | 127–166 | 129–165 | 137–174 | 139–177 | 150–188 | 151–189 |
| Polygenic score, range^†^ |  |  |  |  |  |  |  |  |  |  |
| ASD-PGS | –3·55 to 3·60 | –3·70 to 3·53 | –3·55 to 3·60 | –3·70 to 3·53 | –3·55 to 3·60 | –3·70 to 3·53 | –3·55 to 3·60 | –3·70 to 3·53 | –3·05 to 3·60 | –3·70 to 2·88 |
| ADHD-PGS | –4·07 to 3·52 | –3·66 to 4·27 | –4·07 to 3·48 | –3·66 to 4·27 | –4·07 to 3·52 | –3·66 to 4·27 | –4·07 to 3·52 | –3·66 to 4·27 | –4·07 to 3·52 | –3·02 to 4·27 |
| Pubertal stage (PDS)^‡^ |  |  |  |  |  |  |  |  |  |  |
| Participants with data, n | 3644 | 2646 | 3566 | 2981 | 3721 | 3044 | 3515 | 2918 | 1648 | 1395 |
| Median (IQR) | 2 (1–2) | 2 (1–3) | 2 (1–2) | 3 (2–3) | 2 (2–3) | 3 (3–4) | 3 (2–3) | 4 (3–4) | 3 (3–4) | 4 (4–4) |
| Prepubertal | 1084 (29·7%) | 689 (26·0%) | 1027 (28·8%) | 420 (14·1%) | 792 (21·3%) | 126 (4·1%) | 341 (9·7%) | 42 (1·4%) | 38 (2·3%) | 3 (0·2%) |
| Early pubertal | 1734 (47·6%) | 709 (26·8%) | 1664 (46·7%) | 589 (19·8%) | 1526 (41·0%) | 296 (9·7%) | 1011 (28·8%) | 91 (3·1%) | 195 (11·8%) | 5 (0·4%) |
| Midpubertal | 759 (20·8%) | 1171 (44·3%) | 804 (22·5%) | 1583 (53·1%) | 1246 (33·5%) | 1452 (47·7%) | 1643 (46·7%) | 826 (28·3%) | 867 (52·6%) | 120 (8·6%) |
| Late pubertal | 60 (1·6%) | 70 (2·6%) | 66 (1·9%) | 375 (12·6%) | 151 (4·1%) | 1116 (36·7%) | 509 (14·5%) | 1812 (62·1%) | 538 (32·6%) | 1047 (75·1%) |
| Postpubertal | 7 (0·2%) | 7 (0·3%) | 5 (0·1%) | 14 (0·5%) | 6 (0·2%) | 54 (1·8%) | 11 (0·3%) | 147 (5·0%) | 10 (0·6%) | 220 (15·8%) |
| Salivary testosterone, pg/mL^§^ |  |  |  |  |  |  |  |  |  |  |
| Participants with data, n | 3965 | 3551 | 3743 | 3300 | 2627 | 2304 | 640 | 558 | 854 | 742 |
| Mean (SD) | 31·8 (19·4) | 35·7 (18·0) | 39·5 (25·5) | 42·4 (20·6) | 52·5 (33·4) | 49·6 (21·7) | 71·6 (40·7) | 56·2 (25·8) | 107·8 (60·3) | 62·1 (29·6) |
| Range | 0·0–548·1 | 0·0–205·3 | 2·5–615·1 | 0·0–461·1 | 0·0–494·1 | 0·0–183·2 | 0·0–251·1 | 11·1–223·7 | 0·0–418·8 | 11·4–216·8 |
| Salivary oestradiol, pg/mL^§^ |  |  |  |  |  |  |  |  |  |  |
| Participants with data, n | ·· | 3552 | ·· | 3288 | ·· | 2294 | ·· | 554 | ·· | 730 |
| Mean (SD) | ·· | 1·01 (0·52) | ·· | 0·96 (0·54) | ·· | 1·03 (0·58) | ·· | 1·22 (0·56) | ·· | 1·24 (0·55) |
| Range | ·· | 0·00–6·42 | ·· | 0·00–6·08 | ·· | 0·00–5·29 | ·· | 0·00–3·15 | ·· | 0·00–5·08 |

Data are n (%), mean (SD), median (IQR) or range. Percentages for genetic ancestry use the participants at that visit as the denominator; percentages for pubertal stage use participants with PDS data. ABCD recruited children aged 9–10 years between 2016 and 2018 on a rolling basis, so follow-up visits for different participants fall in overlapping calendar years. Sex is sex assigned at birth, as reported by the parent or primary caregiver. Genetic ancestry was assigned by ADMIXTURE with 1000 Genomes Project reference populations, using maximum-likelihood assignment. ^*^Only the subset of participants whose data had been released at the time of analysis; the lower number does not reflect attrition. ^†^Computed once from baseline genotype data and standardised within each ancestry group (mean 0, SD 1); available for all participants at every visit, so ranges differ between visits only because the participants differ. ^‡^Youth report. ^§^Mean of two saliva samples collected at each visit; oestradiol was measured in females only. ABCD=Adolescent Brain Cognitive Development Study. ADHD=attention-deficit hyperactivity disorder. ASD=autism spectrum disorder. PDS=Pubertal Development Scale. PGS=polygenic score.
