## Supplementary material for "Developmental and hormonal moderation of phenotypic associations with autism polygenic risk scores in an ancestrally diverse adolescent cohort: a phenome-wide association study": Table 2

**Table 2: Phenotypes with FDR-significant ASD-PGS × pubertal stage interactions in girls**

| **Phenotype** | **Visit** | **Interaction term** | **β (95% CI)** | **q value** | **ASD-PGS main effect, β (95% CI)** | **Ancestry groups (interaction estimate)** |
| --- | --- | --- | --- | --- | --- | --- |
| **ASD-PGS main effect, pubertal stage main effect, and interaction significant** | | | | | | |
| *Physical health* | | | | | | |
| “Knocked Unconscious How many times?”  *medhx_ss_6j_times_p_l* | Year 4 | Linear  Quadratic | 1·59 (1·40–1·77)  −0·71 (−0·80 to −0·61) | <0·0001  <0·0001 | −0·71 (−0·79 to −0·63)* | AMR only |
| *Substance use* | | | | | | |
| “Electronic nicotine or vaping products such as e-cigarettes, vape pens or Juuls?”  *su_des_h2_ecig_adult_p* | Year 2 | Quadratic  Cubic | 0·28 (0·22–0·35)  −0·15 (−0·21 to −0·09) | <0·0001  0·0017 | 0·12 (0·09–0·14)* | Meta-analysis: AFR, AMR, EUR  Meta-analysis: AFR, EUR |
| **Interaction and ASD-PGS main effect significant** | | | | | | |
| *Physical health* | | | | | | |
| “group_fd_friedpotatoes_total_grams”  *bkfs_group_fd_friedpotatoes_total_grams_y* | Year 3 | Linear  Quadratic | −24·0 (−30·8 to −17·2)  20·5 (14·7–26·3) | <0·0001  <0·0001 | 8·42 (5·93–10·9)* | Meta-analysis: AFR, AMR, EUR |
| **Interaction and pubertal stage main effect significant** | | | | | | |
| *Physical health* | | | | | | |
| “Sleep Hyperhydrosis (SHY) SUM: sleepdisturb9_p + sleepdisturb16_p; Validation: All items must be answered”  *sds_p_ss_shy* | Year 4 | Quartic | 3·99 (2·45–5·53) | <0·0001 | −0·23 (−0·86 to 0·41) | AMR only |
| *Substance use* | | | | | | |
| “Quantification of mass spectrometry results for Cannabidiol (CBD) (unit: pg/1mg)”  *su_y_hair_qnt_can_001* | Year 3 | Linear | −7·05 (−9·68 to −4·43) | <0·0001 | −0·22 (−0·59 to 0·15) | Meta-analysis: AMR, EUR |
| “Marijuana Oils or Concentrates such as hash oil, butane, hash oil, dabs, shatter, Co2 oil (non-medical)?”  *su_des_conc_adult_p* | Year 4 | Quartic | 8·69 (5·27–12·1) | 0·00013 | −0·02 (−0·07 to 0·02) | AMR only |
| “Hallucinogen drugs that cause people to see or experience things that are not real such as LSD or acid, magic mushrooms, salvia, PCP or angel dust, peyote, mescaline, DMT, AMT or Foxy.”  *su_des_hall_adult_p* | Year 4 | Quartic | 3·62 (1·57–5·67) | 0·044 | 0·0015 (−0·21 to 0·22) | AMR only |
| “Hallucinogen drugs that cause people to see or experience things that are not real such as LSD or acid, magic mushrooms, salvia, PCP or angel dust, peyote, mescaline, DMT, AMT or Foxy.”  *su_des_hall_youth_p* | Year 4 | Quartic | 1·82 (0·89–2·76) | 0·011 | −0·004 (−0·09 to 0·08) | AMR only |
| “Inhalants such as liquids, sprays, and gases that people sniff or inhale to get high. This includes substances like poppers, correction fluid, gasoline, glue, shoe polish, spray paints, nitrous oxide or whippits.”  *su_des_inhalant_adult_p* | Year 4 | Quartic | 3·65 (1·79–5·51) | 0·011 | −1·49 (−4·57 to 1·59) | AMR only |
| “Inhalants such as liquids, sprays, and gases that people sniff or inhale to get high. This includes substances like poppers, correction fluid, gasoline, glue, shoe polish, spray paints, nitrous oxide or whippits.”  *su_des_inhalant_youth_p* | Year 4 | Quartic | 1·82 (0·89–2·76) | 0·011 | 0·0018 (−0·06 to 0·06) | AMR only |
| “Fake marijuana or synthetics such as K2 and spice?”  *su_des_mj_syn_adult_p* | Year 4 | Quartic | 3·65 (1·79–5·51) | 0·011 | −1·49 (−4·57 to 1·59) | AMR only |
| “Fake marijuana or synthetics such as K2 and spice?”  *su_des_mj_syn_youth_p* | Year 4 | Quartic | 1·82 (0·89–2·76) | 0·011 | 0·0004 (−0·06 to 0·06) | AMR only |
| “Heroin or opium?”  *su_des_opi_adult_p* | Year 4 | Quartic | 3·73 (1·67–5·78) | 0·032 | 0·00082 (−0·08 to 0·08) | AMR only |
| “Heroin or opium?”  *su_des_opi_youth_p* | Year 4 | Quartic | 1·82 (0·89–2·76) | 0·011 | −0·74 (−2·28 to 0·80) | AMR only |
| “Other drugs such as ecstasy/MDMA, ketamine, GHB?”  *su_des_other_adult_p* | Year 4 | Quartic | 3·65 (1·79–5·51) | 0·011 | −0·0058 (−0·09 to 0·08) | AMR only |
| “Other tobacco products such as cigars, cigarillos, hookah with tobacco or pipe tobacco”  *su_des_otob_youth_p* | Year 4 | Quartic | 1·82 (0·89–2·76) | 0·011 | −0·04 (−0·08 to 0·00056) | AMR only |
| “Prescription pain relievers such as Vicodin, Lortab, Norco, Hydrocodone, Oxycontin or Percocet, which were NOT prescribed to the person by a doctor?”  *su_des_pr_no_presc_youth_p* | Year 4 | Quartic | 1·82 (0·89–2·76) | 0·011 | −0·0025 (−0·02 to 0·02) | AMR only |
| “Smokeless tobacco, chew or snus?”  *su_des_snus_youth_p* | Year 4 | Quartic | 1·83 (0·95–2·72) | 0·006 | −0·0035 (−0·06 to 0·05) | AMR only |
| “Stimulant prescription drugs such as Ritalin, Adderall, ephedrine, which were NOT prescribed to the person by a doctor?”  *su_des_stim_no_presc_adult_p* | Year 4 | Quartic | 3·65 (1·79–5·51) | 0·011 | −0·0016 (−0·08 to 0·08) | AMR only |
| “Stimulant prescription drugs such as Ritalin, Adderall, ephedrine, which were prescribed to the person by a doctor?”  *su_des_stim_presc_youth_p* | Year 4 | Linear | −0·04 (−0·06 to −0·02) | 0·049 | 0·0018 (−0·0039 to 0·0075) | Meta-analysis: AFR, AMR, EAS, EUR |
| “Prescription anxiolytics, tranquilizers such as Xanax, Ativan, Valium, Rohypnol or sleeping pills, which were NOT prescribed to the person by a doctor?”  *su_des_tranq_no_presc_youth_p* | Year 4 | Quartic | 1·82 (0·89–2·76) | 0·011 | −0·0022 (−0·03 to 0·03) | AMR only |
| **Interaction term only significant** | | | | | | |
| *Mental health* | | | | | | |
| “How many friends that are another gender do you have (for example, nonbinary)?”  *resiliency7a_y* | Year 2 | Quartic | −5·03 (−6·71 to −3·35) | <0·0001 | 0·14 (−0·71 to 1·00) | EUR only |
| “For how long did your child avoid or feel like avoiding any of these situations back then? Please enter weeks, months, or years.”  *ksads_agorap_raw_1807_p* | Baseline | Quartic | −0·0018 (−0·0023 to −0·0013) | <0·0001 | 0·00075 (0·00033–0·0012) | AFR only |
| “How long did your child's feeling anxious in social situations last back then? Please enter weeks, months, or years.”  *ksads_sad_raw_1894_p* | Baseline | Quartic | −0·25 (−0·36 to −0·15) | 0·0037 | 0·11 (−0·01 to 0·22) | AFR only |
| *Physical health* | | | | | | |
| “group_fd_candynbars_total_grams”  *bkfs_group_fd_candynbars_total_grams_y* | Year 3 | Linear  Quadratic | −7·20 (−10·9 to −3·44)  6·50 (3·32–9·67) | 0·049  0·02 | 2·33 (0·96–3·70) | Meta-analysis: AFR, AMR, EUR |
| “potato_ce”  *bkfs_potato_ce_y* | Year 3 | Linear | −0·20 (−0·29 to −0·10) | 0·013 | 0·06 (0·03–0·10) | Meta-analysis: AFR, AMR, EUR |
| “group_fd_cerealnotwgnotsweet_total_grams”  *bkfs_group_fd_cerealnotwgnotsweet_total_grams_y* | Year 4 | Cubic | 12·3 (7·24–17·4) | 0·0002 | −2·63 (−12·4 to 7·16) | Meta-analysis: AMR, EUR |
| “Falls : How many times?”  *medhx_ss_6f_times_p* | Baseline | Quartic | −0·98 (−1·37 to −0·59) | 0·001 | −0·12 (−0·90 to 0·66) | AFR only |
| *Substance use* | | | | | | |
| “Number of use days, estimated period blunts on use days”  *tlfb_cal_scr_blunt_ud_est* | Year 4 | Linear | 0·58 (0·32–0·83) | 0·0033 | 0·0069 (−0·06 to 0·08) | EUR only |
| “Number of use days, estimated period E-cigarettes on use days”  *tlfb_cal_scr_ecig_ud_est* | Year 4 | Linear | 22·6 (14·3–30·9) | 0·00014 | 0·46 (−1·78 to 2·70) | EUR only |

Data are β (95% CI) for the change in each outcome per 1 SD increase in ASD-PGS, for each orthogonal polynomial contrast of pubertal stage (Pubertal Development Scale, five ordered stages) at which the ASD-PGS × pubertal stage interaction reached FDR significance. Only interaction contrasts with q<0·05 are shown; all contrasts are reported in the appendix. All outcomes in this table are continuous. Models were adjusted for principal components 1–5. Ancestry groups are those combined in random-effects meta-analysis (restricted maximum likelihood) for the interaction estimate, or the single ancestry group with sufficient data; for single-ancestry estimates, 95% CIs are β±1·96 SE. q values are Benjamini–Hochberg false discovery rate-adjusted p values. 18 further phenotypes with FDR-significant interaction terms whose models did not converge (any |β| or SE >1000, or SE <10⁻⁸) are reported in the appendix only. Phenotype descriptions are quoted from the phenotype labels in the ABCD data dictionary (English text only), with the ABCD variable name below each.

ASD=autism spectrum disorder. PGS=polygenic score. FDR=false discovery rate. AFR=African. AMR=admixed American. EAS=East Asian. EUR=European.

*FDR-significant ASD-PGS main effect (q<0·05).
